# Blood Pressure Variability, Visit Intensity, and Mortality Prediction in Patients with Hypertension

**DOI:** 10.64898/2026.12.26.26371530

**Authors:** Jiancheng Ye, Sai Praneeth Kumar

**Author notes:** Corresponding author: Jiancheng Ye, PhD, Weill Cornell Medicine, Cornell University, New York, NY, USA.

## Abstract

**Background:** Visit-to-visit blood pressure variability (BPV) is associated with cardiovascular events and death. In electronic health records (EHRs), BPV also reflects the timing and frequency of blood pressure (BP) measurements. It remains unclear whether EHR-derived BPV improves machine learning models for mortality prediction or whether these models remain calibrated over time.

**Methods:** This retrospective cohort study included adults with hypertension and repeated outpatient BP measurements in MIMIC-IV. We developed elastic-net logistic regression, random forest, and XGBoost models for 1-year all-cause mortality using 50 candidate predictors, including 10 BPV indices. We trained models in the 2008 - 2016 anchor-year groups and validated them once in 2017 - 2019. Analyses covered discrimination, calibration, net benefit, threshold-based performance, predictor importance, feature-set ablation, and subgroup performance.

**Results:** Within 1 year, 2,067 of 23,767 patients (8.7%) died, including 383 of 4,312 validation patients. XGBoost had the best discrimination (area under the receiver operating characteristic curve [AUROC] 0.876, 95% CI 0.857-0.894; area under the precision-recall curve [AUPRC] 0.513, 0.458-0.571). All models had worse Brier scores than the prevalence-only reference. At the prespecified threshold, XGBoost sensitivity was 0.849 and positive predictive value was 0.230. Removing the 10 BPV indices had little effect on discrimination (AUROC change -0.0002; AUPRC change -0.007). Removing the number of BP measurement dates and the BP observation span reduced the AUROC by 0.045 and the AUPRC by 0.152. Performance was similar by sex but varied by race or insurance.

**Conclusions:** In this temporal validation study, EHR-derived BPV added no predictive information for 1-year mortality. The strongest predictors reflected the intensity of health care contact, and models substantially overestimated risk. Studies of EHR-derived BPV should distinguish physiological variability from the measurement process and report calibration and subgroup performance alongside discrimination.

## INTRODUCTION

Hypertension affects approximately 1.3 billion adults aged 30–79 years worldwide and is a major modifiable risk factor for cardiovascular disease and premature death [1]. Clinicians have traditionally assessed risk in patients with hypertension using mean blood pressure (BP), although BP fluctuates from visit to visit. Post hoc analyses of randomized trials, population-based cohort studies, and meta-analyses have linked visit-to-visit BP variability (BPV) to stroke, cardiovascular events, and all-cause mortality independently of mean BP [2–5]. Common measures of BPV include the standard deviation (SD), coefficient of variation (CV), average real variability (ARV), and variability independent of the mean (VIM) [2, 6, 7]. The QRISK3 cardiovascular risk algorithm includes the SD of repeated systolic BP measurements as a predictor [8].

Electronic health records (EHRs) provide repeated BP measurements for large populations, making them a useful source of BPV estimates for machine learning (ML) models of prognosis [9, 10]. However, a patient’s health and contact with the health system influence when, where, and how often clinicians measure BP [11, 12]. In a study at two Boston hospitals, the timing of laboratory orders predicted 3-year survival more accurately than the results themselves for most tests [13]. Similar considerations apply to BPV estimates derived from routine care. Patients whose BP is measured frequently, over short intervals, or during acute care are likely to have both more variable readings and a higher risk of death [14]. These patterns make it difficult to distinguish the contribution of physiological variability from that of the intensity of health care contact. Discrimination alone cannot establish how much a model relies on either source of information.

Methodological guidance for clinical prediction models emphasizes the limitations of assessing discrimination in the development data alone. Studies should evaluate models in a different period or setting, assess calibration, clinical utility, and performance in relevant subgroups, and clearly define predictors and outcomes [15–19]. Flexible ML algorithms have shown no consistent advantage over logistic regression in clinical prediction [20, 21]. Even a model with high discrimination can mislead clinical decisions if its risk estimates are poorly calibrated [18]. Subgroup performance warrants particular attention in EHR-based studies because both demographic documentation and health care use vary across populations [22–24]. It remains unclear whether EHR-derived BPV adds prognostic information after accounting for the intensity of health care contact or whether ML models based on these data maintain calibration and consistent subgroup performance over time. Using the Medical Information Mart for Intensive Care IV (MIMIC-IV) database, we developed elastic-net logistic regression, random forest, and XGBoost models to predict 1-year all-cause mortality in patients with hypertension. We validated each model once in a later period and assessed discrimination, calibration, overall accuracy, and clinical utility. We used predictor importance and feature-set ablation analyses to distinguish the contributions of BPV and contact intensity. We also examined performance by sex, race, and insurance category.

## METHODS

### Study design, data source, and reporting

We conducted a retrospective prognostic modeling study using MIMIC-IV, a deidentified EHR database of patients admitted to Beth Israel Deaconess Medical Center (BIDMC) in Boston, Massachusetts, between 2008 and 2019 [25, 26]. We accessed the database through PhysioNet [27] and used the hospital, intensive care unit (ICU), and Online Medical Record (OMR) modules. The OMR contains BP, height, weight, and body mass index (BMI) measurements from outpatient and inpatient care. To protect patient privacy, MIMIC-IV shifts dates and assigns each patient to a 3-year anchor-year group that approximates the actual period of care [25]. We followed the TRIPOD+AI and RECORD reporting guidelines [28]. Figure 1 summarizes the study design.

**Figure 1.**
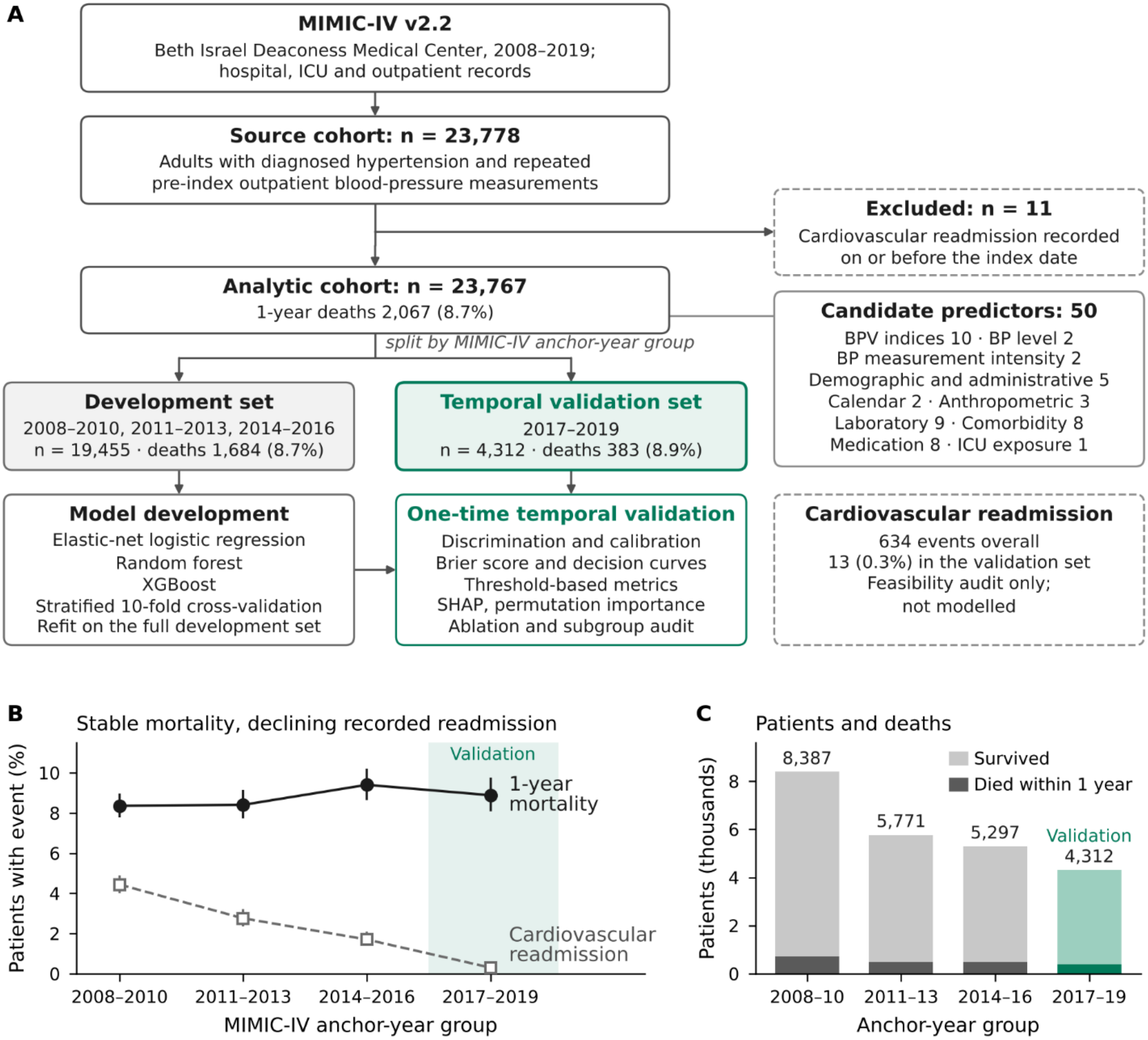
Study design, cohort flow and outcome frequency across anchor-year groups. (A) Derivation of the analytic cohort from MIMIC-IV v2.2, temporal partition, candidate predictors and analysis components. The index date marks the end of the pre-index blood pressure measurement window used to compute blood pressure variability and the start of the 1-year follow-up. (B) Proportion of patients who died within 1 year and who had a recorded cardiovascular readmission within 1 year, by MIMIC-IV anchor-year group; error bars are Wilson 95% confidence intervals, and the shaded group (2017–2019) is the temporal validation set. (C) Number of patients and deaths per anchor-year group; the green bar denotes the validation set. BP, blood pressure; BPV, blood pressure variability; ICU, intensive care unit; SHAP, Shapley additive explanations.

### Study population and index date

We drew the analytic cohort from the cohort of adults with a documented diagnosis of hypertension and repeated outpatient BP measurements before the BPV index date. This date marked the end of the BP measurement window and the start of follow-up. The cohort included exclusion flags for pregnancy, end-stage renal disease or dialysis, and lack of follow-up. All 23,778 patients were flagged as eligible for the primary analysis. Before modeling, we confirmed that all patients were at least 18 years old on the index date and that none had died on or before that date. We excluded 11 patients whose first recorded cardiovascular readmission occurred on or before the index date, leaving 23,767 patients (Figure 1A).

### Outcomes

The primary outcome was death from any cause within 365 days after the index date. MIMIC-IV ascertains deaths from hospital records and through linkage to the Massachusetts State Registry of Vital Records and Statistics. It censors death dates 1 year after the patient’s last hospital discharge [25]. We used outcome variables solely to define outcome labels. We also considered cardiovascular readmission within 365 days as a second outcome and examined event counts by anchor-year group to assess the feasibility of modeling it.

### Candidate predictors

We defined 50 candidate predictors using information available on or before the index date (Supplementary Table S1). The 10 BPV indices comprised the SD, ARV [29], VIM [30], and CV of both systolic and diastolic BP, a standardized composite BPV score, and the quartile of the primary BPV index. We also included mean systolic and diastolic BP and 2 contact-intensity variables. The latter were the number of distinct dates with eligible BP measurements and the calendar interval between the first and last eligible measurements (BP observation span). The 5 demographic and administrative variables were age at the index date, age at the MIMIC-IV anchor year, sex, race, and insurance. We obtained race and insurance categories from MIMIC-IV records, using insurance status at the index admission. We assigned patients with no documented category to the “unknown” category, which indicates documentation status and has no demographic interpretation. We included 2 calendar variables (anchor year and anchor-year group), 3 anthropometric measures (height, weight, and BMI), and 9 laboratory values (creatinine, potassium, sodium, glucose, hemoglobin A1c [HbA1c], high-density lipoprotein [HDL] cholesterol, low-density lipoprotein [LDL] cholesterol, total cholesterol, and hemoglobin). The 8 comorbidity variables comprised a comorbidity count and diagnosis code indicators for diabetes, chronic kidney disease, heart failure, prior myocardial infarction, stroke, atrial fibrillation, and chronic obstructive pulmonary disease. The 8 medication variables included the number of antihypertensive classes and indicators for angiotensin-converting enzyme inhibitors or angiotensin receptor blockers, diuretics, calcium channel blockers, β-blockers, other antihypertensive agents, statins, and antiplatelet or anticoagulant agents. The final predictor was ICU exposure before the index date.

### Leakage control and missing data

To prevent information leakage, we excluded 24 fields related to outcomes, follow-up, censoring, index-admission mortality, eligibility, or patient identity. We excluded 2 additional candidate predictors (OMR-derived estimated glomerular filtration rate and troponin) because more than 80% of values were missing. Among retained predictors, the proportions of missing values were highest for HbA1c (41.7%), LDL cholesterol (35.5%), HDL cholesterol (35.5%), total cholesterol (34.8%), height (12.5%), and BMI (8.0%). Each remaining predictor had missing values for fewer than 2% of patients. We imputed missing numeric values with the median and standardized the numeric predictors. For categorical predictors, we imputed missing values with the most frequent category and applied one-hot encoding. We estimated preprocessing parameters separately in each cross-validation training fold and in the full development set, then applied them unchanged to the corresponding held-out data.

### Temporal partition

The development set comprised patients in the 2008–2010, 2011–2013, and 2014–2016 anchor-year groups. We reserved the 2017–2019 group for temporal validation (Figure 1). Validation in a later period approximates prospective use within the same health system. Because each deidentified anchor-year group spans 3 years, the partition separates patients only approximately in calendar time. We did not use the validation set to fit models, specify hyperparameters, or select thresholds.

### Model development

We fitted three models using elastic-net penalized logistic regression [29], random forest [31], and gradient-boosted decision trees (XGBoost) [32]. For elastic-net regression, we used stochastic gradient descent with logistic loss, a regularization strength of 0.0005, an L1 ratio of 0.5, and a maximum of 1,000 iterations. We reserved 10% of the training data for internal validation to guide early stopping. The random forest comprised 60 trees of unrestricted depth, with a minimum leaf size of 20 and √*p* candidate predictors per split. XGBoost used 180 trees with a maximum depth of 3, a learning rate of 0.05, row and column subsampling fractions of 0.85, and a logistic objective. We prespecified all hyperparameters and performed no tuning. To address outcome imbalance, we gave events greater weight in all three models. We used balanced class weights for elastic-net regression and balanced subsample weights for the random forest. For XGBoost, we set the positive-class weight to the ratio of nonevents to events in the development set (17,771/1,684 = 10.55). We implemented the models in Python using scikit-learn [30]and the XGBoost library with a fixed random seed.

We evaluated each algorithm by stratified 10-fold cross-validation in the development set, refitted each model on the full development set, and applied it once to the temporal validation set. We selected the model with the highest area under the receiver operating characteristic curve (AUROC) in temporal validation as the primary model, using the area under the precision–recall curve (AUPRC) to break ties. We used this model for threshold, interpretability, ablation, and subgroup analyses.

### Performance measures

We assessed discrimination using the AUROC [33] and the AUPRC, estimated as average precision [34]. For a noninformative model, the AUPRC equals the outcome prevalence. We assessed overall accuracy using the Brier score [35]. As a reference, we used a model that assigns every patient the observed prevalence *p*, yielding a Brier score of *p*(1 − *p*). The scaled Brier score, 1 − Brier/[*p*(1 − *p*)], measures improvement over this reference. Negative values indicate lower accuracy than the reference [36]. We used logistic regression of the observed outcome on the logit of predicted risk to estimate the calibration intercept and slope jointly [18]. An intercept below 0 indicates risk overestimation. A slope below 1 indicates overly extreme predictions, whereas a slope above 1 indicates overly moderate predictions. For calibration plots, we divided patients into 10 groups by quantiles of predicted risk. For the primary model, we report observed mortality with Wilson 95% confidence intervals (CIs) by decile of predicted risk and compare expected deaths (the sum of predicted risks) with observed deaths.

### Clinical utility and threshold-based performance

We assessed clinical utility using decision curve analysis across threshold probabilities of 0.01 to 0.50. We compared each model’s net benefit with that of treating all patients or treating none [37, 38]. For the primary model, we selected the classification threshold that maximized the Youden index [39] using predictions from the model refitted on the full development set. We applied this threshold unchanged to the validation set and calculated sensitivity, specificity, positive predictive value (PPV), negative predictive value (NPV), false-positive rate (FPR), and false-negative rate (FNR).

### Predictor importance and feature-set ablation

For the primary model, we calculated Shapley additive explanations (SHAP) [40] using the tree-specific algorithm [41] for 500 randomly selected patients from the validation set. A random sample of 500 patients from the development set provided the background data. We report SHAP values on the log-odds scale. We verified additivity numerically in 300 validation patients. The maximum absolute difference between the summed contributions and the model output was 2.1 × 10^−7^ on the probability scale. In a random sample of 1,000 validation patients, we estimated permutation importance as the decrease in AUROC after randomly permuting each of the 50 original predictors. We permuted each categorical predictor as a single variable and performed 4 repetitions per predictor [31]. To assess the contributions of predictor groups, we refitted the primary model on the development set with identical hyperparameters after excluding the 10 BPV indices, the 2 contact-intensity variables, or both groups. We evaluated each reduced model once in the validation set.

### Subgroup performance audit

We examined primary model performance by sex, race, and insurance category as recorded in MIMIC-IV. We calculated estimates only for subgroups with at least 100 patients, 5 events, and 5 nonevents. We used the same global threshold to calculate error rates in every subgroup. To summarize between-group variation, we calculated the range (maximum minus minimum) of each metric across subgroups that met the criteria. We defined the equalized-odds difference as the larger of the two ranges for the true-positive rate and FPR [42]. This descriptive audit was not designed to establish fairness [22, 23].

### Statistical uncertainty and software

We calculated percentile CIs for validation metrics from 1,000 nonparametric bootstrap resamples of patients in the validation set, holding model predictions fixed [43]. We used the same procedure for threshold-based metrics and within each subgroup. We estimated between-model differences in AUROC and AUPRC using a paired bootstrap. To calculate two-sided *P* values, we doubled the smaller of the proportions of resampled differences above and below zero. With 1,000 resamples, *P* values below 0.002 cannot be resolved further and are reported as *P* < 0.002. Because estimates across folds are correlated, we summarize cross-validated metrics using the mean and SD across the 10 folds. Each feature-set ablation yielded a point estimate from a single refit. We conducted the analyses in Python 3.10 using the scikit-learn, XGBoost, and SHAP libraries.

## RESULTS

### Study population and temporal trends

Of the 23,767 patients in the analytic cohort, 2,067 (8.7%) died within 1 year of the index date (Figure 1A; Table 1). The development set included 19,455 patients (1,684 deaths; 8.7%), and the temporal validation set included 4,312 patients (383 deaths; 8.9%). One-year mortality ranged from 8.4% to 9.4% across anchor-year groups (Figure 1B). The proportion of women declined from 57.3% in 2008–2010 to 47.4% in 2017–2019. The prevalence of diabetes (31.4%–34.2%) and chronic kidney disease (14.9%–17.2%) varied little over time (Table 1). In 2008–2010, the most frequently recorded categories were White for race (38.5%) and Medicare for insurance (35.9%). The proportion of patients with no recorded race rose from 45.5% in 2011–2013 to 57.9% in 2014–2016 and 83.3% in 2017–2019. The corresponding proportions with no recorded insurance category were 45.5%, 57.7%, and 83.1%.

**Table 1.** Cohort composition, outcomes and selected characteristics by MIMIC-IV anchor-year group.

| **Characteristic** | **2008–2010** | **2011–2013** | **2014–2016** | **Development set (2008–2016)** | **Validation set (2017–2019)** | **Overall** |
|---|---|---|---|---|---|---|
| Patients, n | 8,387 | 5,771 | 5,297 | 19,455 | 4,312 | 23,767 |
| Death within 1 year | 701 (8.4) | 485 (8.4) | 498 (9.4) | 1,684 (8.7) | 383 (8.9) | 2,067 (8.7) |
| Cardiovascular readmission within 1 year | 372 (4.4) | 159 (2.8) | 90 (1.7) | 621 (3.2) | 13 (0.3) | 634 (2.7) |
| Female sex | 4,805 (57.3) | 2,993 (51.9) | 2,569 (48.5) | 10,367 (53.3) | 2,042 (47.4) | 12,409 (52.2) |
| Diabetes | 2,865 (34.2) | 1,818 (31.5) | 1,665 (31.4) | 6,348 (32.6) | 1,371 (31.8) | 7,719 (32.5) |
| Chronic kidney disease | 1,442 (17.2) | 859 (14.9) | 858 (16.2) | 3,159 (16.2) | 736 (17.1) | 3,895 (16.4) |

Values are n (%) unless otherwise indicated. Anchor-year groups are deidentified 3-year periods of care defined by MIMIC-IV. Diabetes and chronic kidney disease are diagnosis-code flags recorded before the index date. Cardiovascular readmission was assessed for feasibility and was not modeled.

### Cross-validated performance in the development set

In 10-fold cross-validation, XGBoost had the highest mean AUROC (0.883; SD 0.010) and AUPRC (0.515; SD 0.041). The corresponding means were 0.868 and 0.453 for the random forest and 0.814 and 0.312 for elastic-net regression (Table 2). The random forest had the lowest mean Brier score (0.102). All three models exceeded the prevalence-only reference of 0.079 (scaled Brier scores −0.28 to −1.19), indicating that miscalibration was already evident in the development data.

**Table 2.**
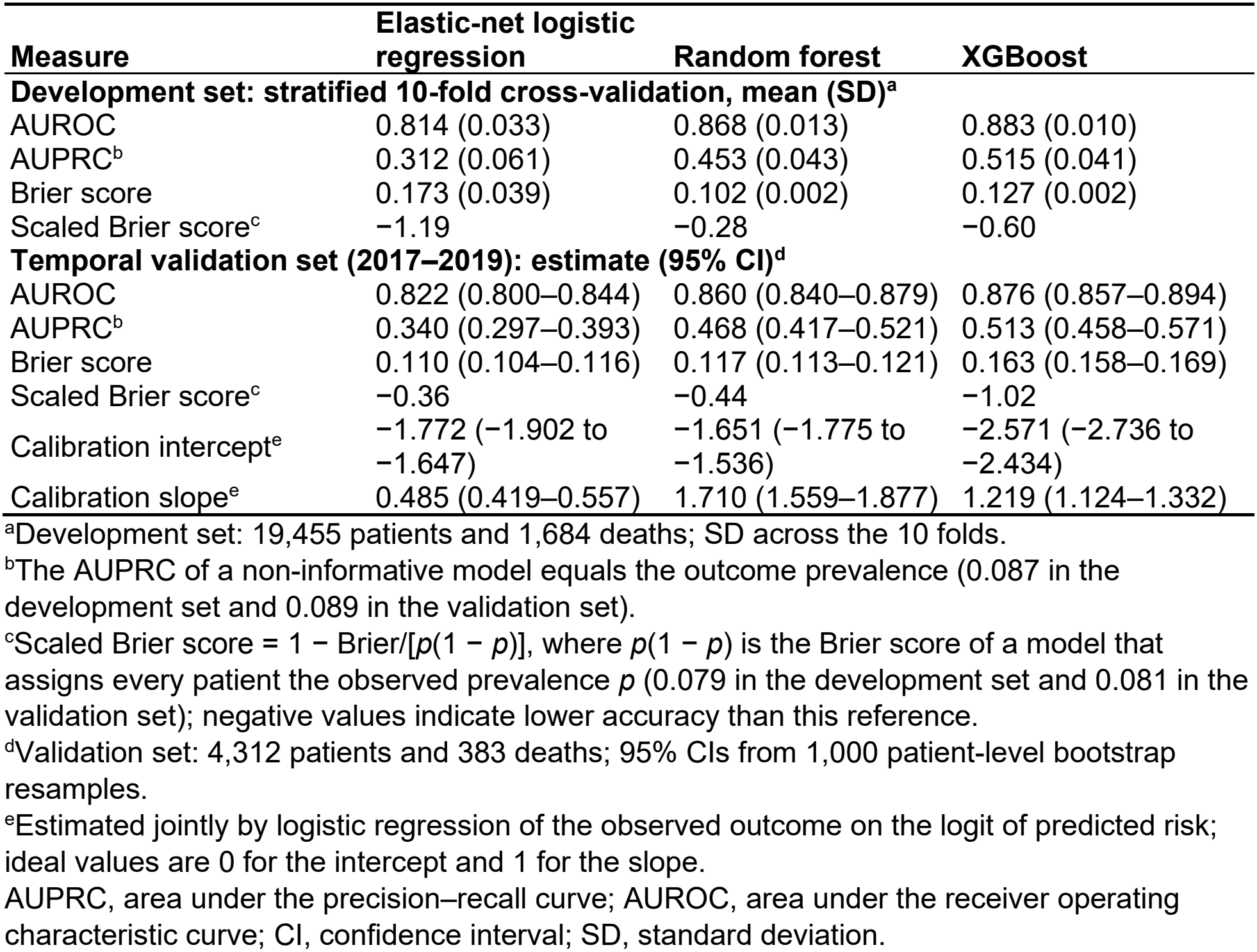
Discrimination, overall accuracy and calibration of the three algorithms in cross-validation and temporal validation.

### Discrimination and overall accuracy in the temporal validation set

In the 2017–2019 validation set, XGBoost again had the highest AUROC (0.876; 95% CI 0.857– 0.894) and AUPRC (0.513; 0.458–0.571). The corresponding estimates were 0.860 (0.840–0.879) and 0.468 (0.417–0.521) for the random forest and 0.822 (0.800–0.844) and 0.340 (0.297–0.393) for elastic-net regression (Table 2; Figures 2A and 2B). Compared with the random forest, XGBoost achieved an AUROC higher by 0.016 (95% CI 0.007–0.025) and an AUPRC higher by 0.045 (0.018–0.072). All pairwise comparisons favored the more flexible algorithm (*P* < 0.002 for each; Supplementary Table S2). Brier scores ranked the models in reverse order. Elastic-net regression had the lowest score (0.110; 0.104–0.116), followed by the random forest (0.117; 0.113–0.121) and XGBoost (0.163; 0.158–0.169). All three scores exceeded the prevalence-only reference of 0.081, with scaled Brier scores of −0.36, −0.44, and −1.02, respectively.

**Figure 2.**
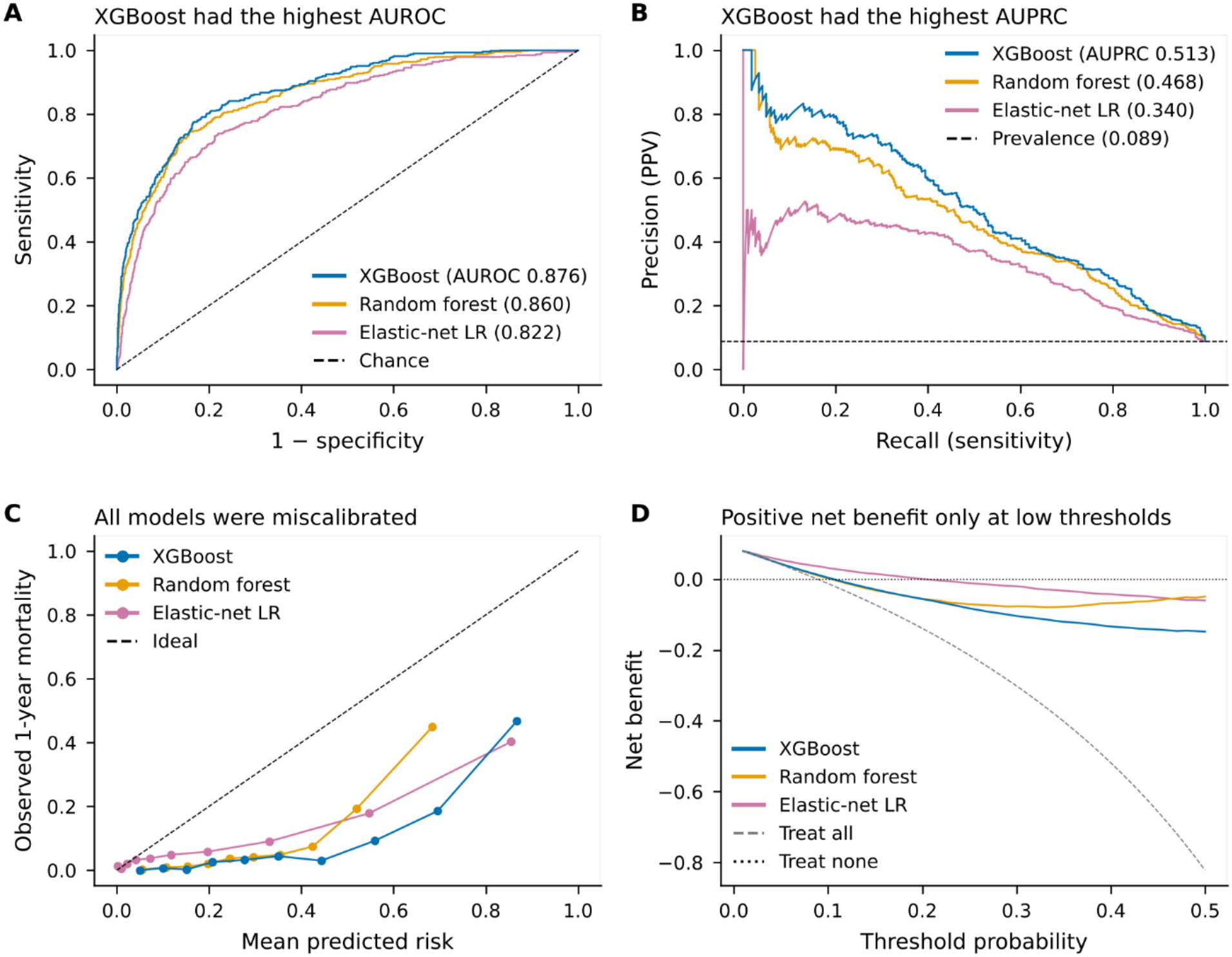
Discrimination, calibration and clinical utility of the three algorithms in the temporal validation set. Models were developed in the 2008–2016 anchor-year groups and applied once to the 2017–2019 validation set (4,312 patients; 383 deaths). (A) Receiver operating characteristic curves. (B) Precision–recall curves; the dashed line marks the outcome prevalence. (C) Calibration plot by 10 quantile-based groups of predicted risk; the dashed line denotes ideal calibration. (D) Decision curves showing net benefit across threshold probabilities compared with treating all or no patients. AUPRC, area under the precision–recall curve; AUROC, area under the receiver operating characteristic curve; LR, logistic regression; PPV, positive predictive value.

### Calibration

All three models systematically overestimated risk (Figure 2C; Table 2). Calibration intercepts were −1.772 (95% CI −1.902 to −1.647) for elastic-net regression, −1.651 (−1.775 to −1.536) for the random forest, and −2.571 (−2.736 to −2.434) for XGBoost. The corresponding calibration slopes were 0.485 (0.419–0.557), 1.710 (1.559–1.877), and 1.219 (1.124–1.332). Predictions were too extreme for elastic-net regression and too moderate for both tree-based models. For XGBoost, the mean predicted risk was 37.0%, compared with an observed mortality of 8.9%. The model predicted 1,597 deaths, whereas 383 occurred (expected-to-observed ratio 4.17). Mean predicted risk exceeded observed mortality in every decile, from 5.0% vs 0.0% in the lowest to 86.7% vs 46.8% in the highest (Figure 3).

**Figure 3.**
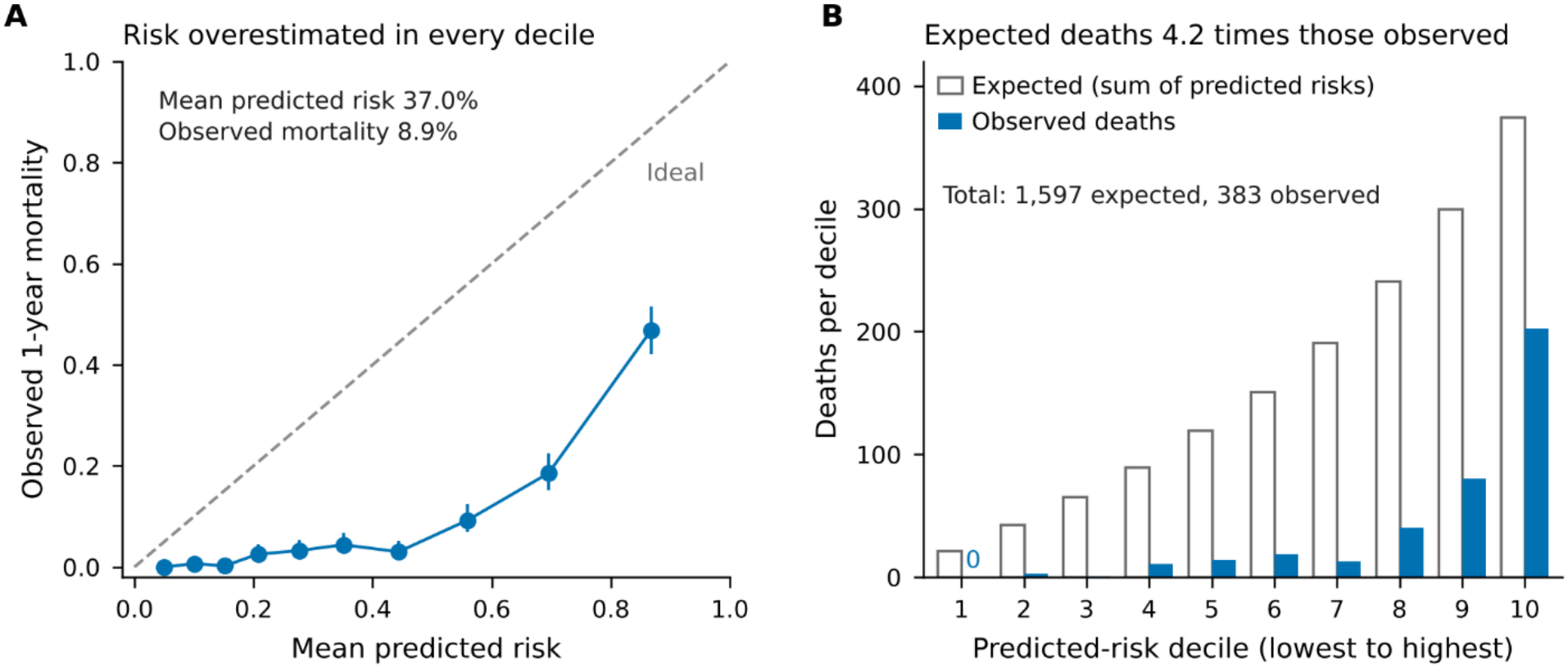
Calibration of the XGBoost model in the temporal validation set. (A) Observed 1-year mortality against mean predicted risk in deciles of predicted risk (431 or 432 patients per decile); error bars are Wilson 95% confidence intervals, and the dashed line denotes ideal calibration. (B) Expected deaths (sum of predicted risks) and observed deaths per decile. The calibration intercept was −2.571 (95% CI −2.736 to −2.434) and the calibration slope 1.219 (1.124–1.332).

### Clinical utility and threshold-based performance

In decision curve analysis, net benefit was positive only at threshold probabilities below approximately 10% for the tree-based models and below approximately 20% for elastic-net regression. At higher thresholds, net benefit was negative, indicating that treating no patients would have yielded greater net benefit (Figure 2D). Despite its lower discrimination, elastic-net regression yielded the greatest net benefit across most of the threshold range.

The threshold that maximized the Youden index for XGBoost in the development set was 0.466 (Table 3). In the validation set, this threshold classified 1,414 patients (32.8%) as high risk and identified 325 of the 383 deaths. Sensitivity was 0.849 (0.811–0.885), specificity was 0.723 (0.709–0.736), PPV was 0.230 (0.207–0.252), and NPV was 0.980 (0.975–0.985). There were 1,089 false positives, or 3.4 per death correctly identified. Sensitivity and specificity were both lower than in the development set (0.876 and 0.807, respectively). We had selected the threshold using predictions for the same patients used to fit the model (apparent AUROC 0.918 vs cross-validated AUROC 0.883).

**Table 3.** Threshold-based performance of the XGBoost model at the development-derived Youden threshold (0.466)

| **Measure** | **Development set (apparent)<sup>a</sup>** | **Temporal validation set** |
|---|---|---|
| Patients, n | 19,455 | 4,312 |
| Deaths within 1 year, n | 1,684 | 383 |
| Classified as high risk, n (%) | 4,899 (25.2) | 1,414 (32.8) |
| True positives, n | 1,475 | 325 |
| False positives, n | 3,424 | 1,089 |
| False negatives, n | 209 | 58 |
| True negatives, n | 14,347 | 2,840 |
| Sensitivity (95% CI) | 0.876 (0.860–0.891) | 0.849 (0.811–0.885) |
| Specificity (95% CI) | 0.807 (0.801–0.813) | 0.723 (0.709–0.736) |
| Positive predictive value (95% CI) | 0.301 (0.289–0.315) | 0.230 (0.207–0.252) |
| Negative predictive value (95% CI) | 0.986 (0.984–0.987) | 0.980 (0.975–0.985) |
| False-negative rate (95% CI) | 0.124 (0.109–0.140) | 0.151 (0.115–0.189) |
| False-positive rate (95% CI) | 0.193 (0.187–0.199) | 0.277 (0.264–0.291) |
| Patients classified as high risk per death identified (1/PPV) | 3.3 | 4.4 |

<sup>a</sup>Predictions of the model refitted on the full development set; the threshold was selected on these predictions by maximizing the Youden index and applied unchanged to the validation set. 95% CIs from 1,000 patient-level bootstrap resamples. CI, confidence interval; PPV, positive predictive value.

### Predictor importance and feature-set ablation

The number of BP measurement dates was the most influential predictor in XGBoost. Permuting this variable reduced the AUROC by a mean of 0.105 (SD 0.012). The next largest mean decreases were for BP observation span (0.030), hemoglobin (0.029), age at the anchor year (0.011), and sodium (0.010) (Table 4; Figure 4B). Race and insurance ranked sixth and seventh. Only one BPV index, VIM of diastolic BP, ranked among the top 20 predictors (19th). SHAP values showed a similar pattern (Figure 4A). More BP measurement dates, a shorter observation span, lower hemoglobin, older age, lower BMI, and lower sodium all contributed to higher predicted risk. Documentation of race as White contributed to higher predicted risk, whereas an undocumented insurance category contributed to lower predicted risk. For HbA1c and HDL cholesterol, both frequently missing, midrange values formed tight clusters of positive SHAP values. This pattern suggests that the model drew information from median values imputed for missing measurements. None of the 19 predictors displayed individually was a BPV index.

**Figure 4.**
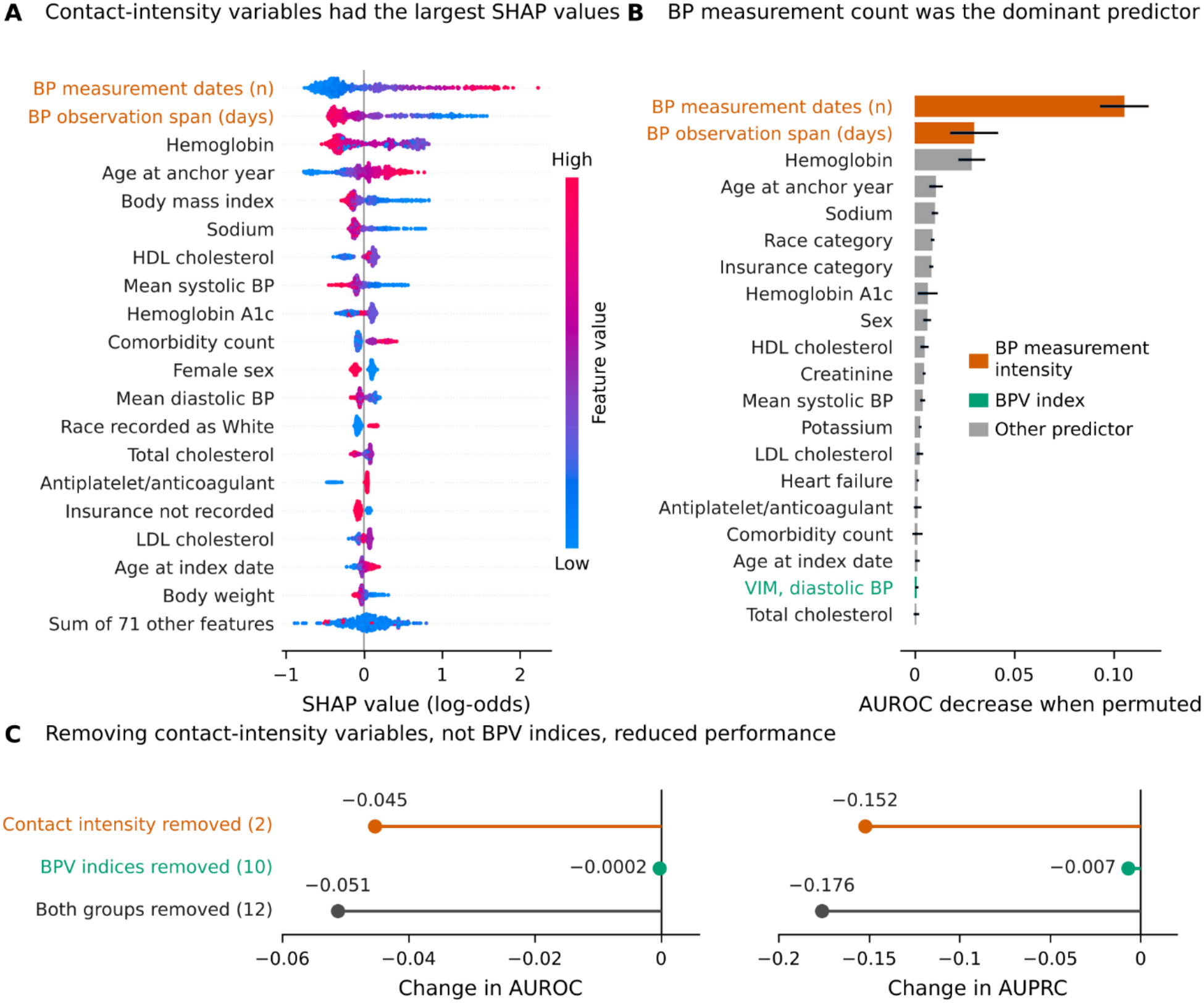
Predictor contributions to the XGBoost model. (A) SHAP values for 500 randomly selected validation patients for the 19 predictors with the largest mean absolute SHAP values and the sum of the remaining 71 encoded predictors; each point is one patient, colored by the value of the predictor, and positive values increase predicted risk on the log-odds scale. (B) Permutation importance of the 20 most important predictors in a random sample of 1,000 validation patients, shown as the mean decrease in AUROC over 4 permutations; error bars are SDs, and colors indicate predictor groups. (C) Change in validation AUROC and AUPRC after refitting the model without the 2 contact-intensity variables (number of BP measurement dates and BP observation span), without the 10 BPV indices, or without both, relative to the full 50-predictor model (AUROC 0.876; AUPRC 0.513). Predictor labels in orange denote BP measurement intensity and in green a BPV index. AUPRC, area under the precision–recall curve; AUROC, area under the receiver operating characteristic curve; BP, blood pressure; BPV, blood pressure variability; HDL, high-density lipoprotein; LDL, low-density lipoprotein; SD, standard deviation; SHAP, Shapley additive explanations; VIM, variability independent of the mean.

**Table 4.** Permutation importance of the eight most influential predictors in the XGBoost model.

| **Rank** | **Predictor** | **Predictor group** | **Decrease in AUROC, mean (SD)** |
|---|---|---|---|
| 1 | Number of BP measurement dates | BP measurement intensity | 0.105 (0.012) |
| 2 | BP observation span | BP measurement intensity | 0.030 (0.012) |
| 3 | Hemoglobin | Laboratory | 0.029 (0.007) |
| 4 | Age at anchor year | Demographic and administrative | 0.011 (0.003) |
| 5 | Sodium | Laboratory | 0.010 (0.002) |
| 6 | Race category | Demographic and administrative | 0.009 (0.001) |
| 7 | Insurance category | Demographic and administrative | 0.008 (0.001) |
| 8 | Hemoglobin A1c | Laboratory | 0.007 (0.005) |

Mean (SD) decrease in validation AUROC over 4 random permutations of each predictor in a random sample of 1,000 validation patients; categorical predictors were permuted as whole variables. The 20 most important predictors are shown in Figure 4B; the highest-ranked BPV index (VIM of diastolic BP) ranked 19th.
AUROC, area under the receiver operating characteristic curve; BP, blood pressure; BPV, blood pressure variability; SD, standard deviation; VIM, variability independent of the mean.

The ablation analyses supported these findings (Table 5; Figure 4C). Excluding all 10 BPV indices left the AUROC essentially unchanged (0.875; change −0.0002) and reduced the AUPRC by 0.007. Excluding the 2 contact-intensity variables reduced the AUROC to 0.830 (change −0.045) and the AUPRC to 0.360 (change −0.152). The Brier score rose from 0.163 to 0.187. Discrimination declined most when we excluded both groups (AUROC 0.825; AUPRC 0.337). Calibration intercepts ranged from −2.587 to −2.476 across the reduced models.

**Table 5.** Temporal-validation performance of the XGBoost model after removal of predictor groups.

| **Predictor set** | **Predictors, n** | **AUROC (change)** | **AUPRC (change)** | **Brier score (change)** | **Calibration intercept** | **Calibration slope** |
|---|---|---|---|---|---|---|
| All candidate predictors | 50 | 0.876 (reference) | 0.513 (reference) | 0.163 (reference) | −2.571 | 1.219 |
| BPV indices removed<sup>a</sup> | 40 | 0.875 (−0.0002) | 0.506 (−0.007) | 0.166 (+0.003) | −2.587 | 1.195 |
| Contact-intensity variables removed<sup>b</sup> | 48 | 0.830 (−0.045) | 0.360 (−0.152) | 0.187 (+0.023) | −2.481 | 1.158 |
| Both groups removed | 38 | 0.825 (−0.051) | 0.337 (−0.176) | 0.191 (+0.027) | −2.476 | 1.116 |

Each model was refitted on the development set with identical hyperparameters and evaluated once in the validation set (4,312 patients; 383 deaths). Changes are differences from the full model computed from unrounded estimates; confidence intervals were not estimated for these single refits.
<sup>a</sup>SD, average real variability, variability independent of the mean and coefficient of variation of systolic and diastolic BP, the composite BPV score and the BPV quartile.
<sup>b</sup>Number of BP measurement dates and BP observation span.
AUPRC, area under the precision–recall curve; AUROC, area under the receiver operating characteristic curve; BP, blood pressure; BPV, blood pressure variability; SD, standard deviation.

### Subgroup performance

XGBoost performed similarly in women and men (AUROC 0.880 vs 0.872; FPR 0.268 vs 0.285; FNR 0.156 vs 0.148; equalized-odds difference 0.017) (Table 6; Figure 5). The analysis by race was limited to patients recorded as White (n = 491) and those with no recorded race (n = 3,590). The remaining 231 patients (5.4%) were distributed across 26 categories, each too small for estimation. They included 87 patients recorded as Black or African American, 31 as Hispanic or Latino, and 25 as Asian (Supplementary Table S3). One-year mortality was higher among patients with any recorded race than among those with no recorded race (25.6% vs 5.5%).

**Figure 5.**
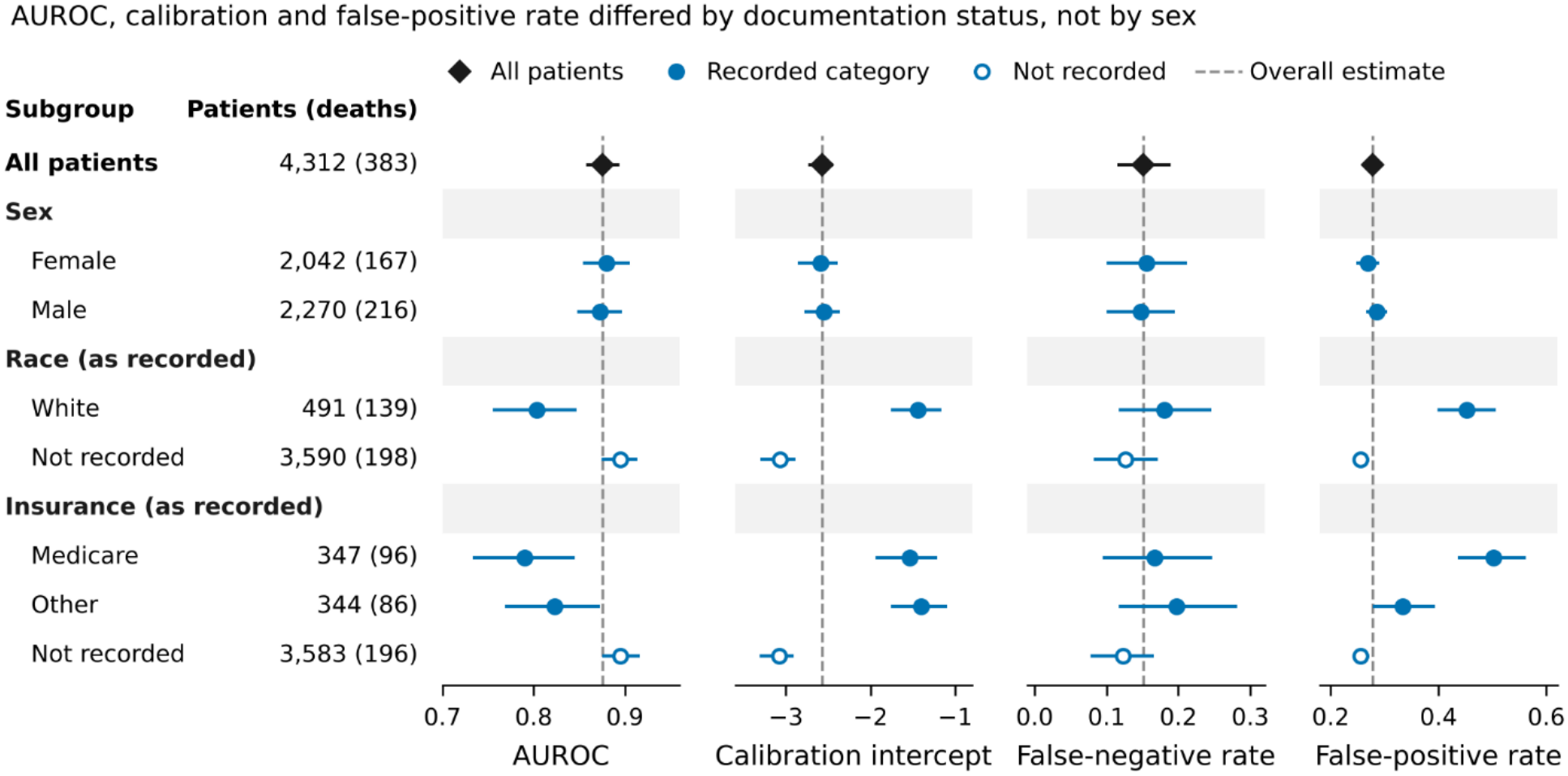
Subgroup performance of the XGBoost model in the temporal validation set. Points show estimates and horizontal bars 95% bootstrap confidence intervals (1,000 resamples) for AUROC, calibration intercept, false-negative rate and false-positive rate; error rates use the development-derived threshold of 0.466. Dashed lines mark the estimate for all patients, and open markers denote categories that were not recorded in the source data. Subgroups were estimated when they contained at least 100 patients, 5 deaths and 5 survivors; the 231 patients in other recorded race categories and the 38 patients with Medicaid did not meet these criteria (Supplementary Table S3). AUROC, area under the receiver operating characteristic curve.

**Table 6.**
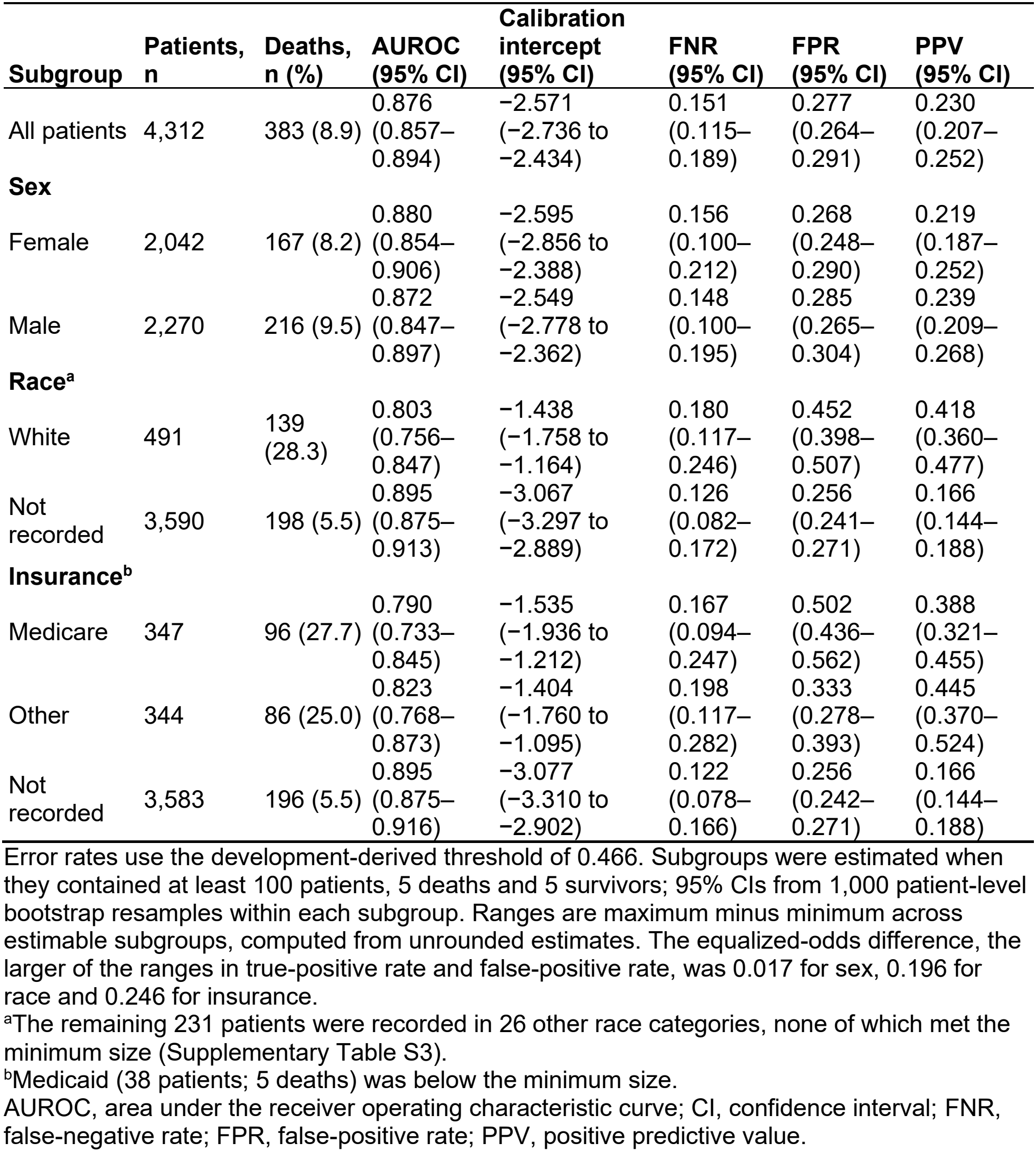
Subgroup performance of the XGBoost model in the temporal validation set.

Compared with patients with no recorded race, those recorded as White had a lower AUROC (0.803 vs 0.895), a higher FPR (0.452 vs 0.256), and a less negative calibration intercept (−1.438 vs −3.067). The equalized-odds difference was 0.196. One-year mortality was 27.7% among patients with Medicare, 25.0% among those with other insurance, and 5.5% among those with no recorded insurance category. Across these groups, the AUROC ranged from 0.790 to 0.895 and the FPR from 0.256 to 0.502 (equalized-odds difference 0.246).

## DISCUSSION

### Principal findings

In temporal validation among 4,312 patients with hypertension, XGBoost discriminated well between patients who died within 1 year and those who survived (AUROC 0.876), outperforming both the random forest and elastic-net regression. Four findings qualify this result. First, BPV indices added no measurable predictive information. The two most influential predictors described the intensity of BP measurement, and removing them reduced the AUPRC by about 30% (from 0.513 to 0.360). Second, all models were poorly calibrated. XGBoost predicted roughly four times as many deaths as occurred and had a worse Brier score than a model that assigned every patient the average risk. Third, net benefit was positive only at low threshold probabilities, where the better-calibrated elastic-net model performed best despite its lower discrimination. Fourth, performance varied more by documentation of race or insurance than by sex. We could not evaluate performance in racial and ethnic minority groups.

### Intensity of health care contact and blood pressure variability

The importance of the number of BP measurement dates and the observation span is consistent with evidence that patterns of care strongly influence EHR data [9, 13]. Many BP measurements over a short period suggest frequent or recent encounters, often during acute illness. A long observation span suggests sustained outpatient follow-up [44]. Both variables characterize the care a patient receives, and their predictive value depends on local scheduling, measurement, and documentation practices [45, 46]. Their associations with mortality are therefore unlikely to remain constant across health systems or over time [47, 48]. In clinical use, changes in care processes could alter model predictions even if patients’ underlying risks remained unchanged [49]. Changes in hypertension care delivery can alter follow-up patterns,[50] as illustrated by improvements in patient retention during implementation of multicomponent hypertension program [51, 52]. MIMIC-IV also captures out-of-hospital deaths only up to 1 year after the last hospital discharge [25]. Consequently, the completeness of mortality ascertainment may depend on how recently a patient had contact with the hospital, which could partly explain the predictive value of contact intensity. The lack of incremental predictive information from BPV is consistent with prior evidence linking BPV to adverse outcomes [2–5]. Most of that evidence comes from standardized measurements taken at regular intervals. Even an independent association with mortality may add little to discrimination when a model already includes strong predictors. In routine care, the number, spacing, and setting of BP measurements vary. This variation introduces noise into BPV estimates. Measurement intensity, mean BP, and comorbidity already capture some of the information conveyed by these estimates. In our models, once these variables were available, BPV as derived from the EHR added no useful information for predicting 1-year mortality. This finding does not imply that BPV lacks biological relevance. Studies evaluating EHR-derived BPV as a prognostic marker should standardize the measurement window and number of readings, account for the measurement setting, and report results with and without contact-intensity variables.

### Calibration, clinical utility, and model choice

The large negative calibration intercepts are consistent with the correction for class imbalance used during training. Weighting events inversely to their frequency is equivalent to training on data with balanced outcome classes. For a model that minimizes weighted log loss, this weighting increases the predicted log odds by approximately the logarithm of the weight ratio [53],in this case ln(10.55) ≈ 2.36. Simulation studies have shown that correcting for class imbalance can substantially inflate risk estimates without improving discrimination [54]. Although calibration often drifts over time in clinical prediction models [55], Brier scores in our study already exceeded the prevalence-only reference during cross-validation. This finding suggests that model training accounted for most of the miscalibration. Because calibration slopes also differed from 1, adjusting the intercept alone would be insufficient.

Miscalibration also explains the decision curve findings. At low threshold probabilities, inflated risk estimates cause many low-risk patients to be classified as high risk. Although XGBoost ranked patients more accurately, the better-calibrated elastic-net model yielded greater net benefit [56]. The AUROC gains with XGBoost over the random forest (0.016) and elastic-net regression (0.054) were statistically significant but modest. These results accord with evidence that flexible algorithms offer limited and inconsistent gains over regression in clinical prediction [20]. At the Youden threshold, the model would have flagged about one-third of validation patients, with 3.4 false positives per death identified. We selected this threshold using predictions for the patients on whom the model was trained, which overstated performance (apparent AUROC 0.918 vs 0.883 in cross-validation). Specificity declined from 0.807 in development to 0.723 in validation, underscoring the need to select thresholds using held-out predictions and reassess them over time.

### Subgroup performance and documentation status

Subgroup performance varied with documentation status. More than 80% of patients in the validation set lacked a recorded race or insurance category. One-year mortality was 5.5% both among patients without a recorded race and among those without a recorded insurance category. The corresponding rates among patients with documented race and those with documented insurance were 25.6% and 25.7%, respectively. SHAP values for patients recorded as White and for those without a recorded insurance category indicated that XGBoost used documentation status in its predictions. Differences in case mix and data completeness likely explain much of the variation in AUROC, FPR, and calibration between patients with and without recorded categories. These comparisons cannot establish differences between racial groups or insurance types or provide evidence for or against fairness [22, 23, 57]. Previous work in critically ill patients with hypertension has examined how feature selection influences model interpretability and differences in predictive performance across demographic groups [47]. Only the White category included at least 100 validation patients. We therefore could not assess performance in Black, Hispanic, Asian, or other groups, a substantial limitation for a model intended for diverse populations. Missing laboratory measurements also appeared to carry prognostic information [58].

### Limitations

There are several limitations. First, the data came from a single academic health system, the temporal validation cannot establish whether the models generalize to other settings. Second, BP measurements came from routine care without standardized protocols. Third, mortality ascertainment relied on hospital records and state registry linkage, with censoring 1 year after the last discharge. We may therefore have missed out-of-hospital deaths among patients without recent hospital contact. Fourth, we estimated SHAP values and permutation importance in subsamples. Correlations among predictors affect both measures, which describe model behavior and cannot establish causality.

## CONCLUSIONS

In temporal validation among patients with hypertension, ML models discriminated well between patients who died within 1 year and those who survived, but substantially overestimated risk. The most influential predictors described how intensively BP was measured. EHR-derived BPV indices added no measurable predictive information. Evaluations of EHR-based prognostic models should report calibration, clinical utility, subgroup performance, and sensitivity to variables describing the measurement process alongside discrimination.

## Data Availability

https://mimic.physionet.org/

## DECLARATIONS

### Ethics approval and consent to participate

Not applicable.

### Consent for publication

This study used data from the MIMIC-IV database, a publicly available, de-identified database. As the study involved secondary analysis of existing de-identified data and did not involve direct interaction with human participants or access to identifiable private information, informed consent and Institutional Review Board (IRB) approval were waived.

### Availability of data and materials

All data are available at Medical Information Mart for Intensive Care: https://mimic.physionet.org/. The code is available at: https://github.com/rspraneethk2076/MIMIC-IV_TEMPORAL_VALIDATION_PAPER2.

## Authors’ contributions

JY developed the study. SK and JY contributed to the data analyses, interpretation of the results, and the writing of the manuscript. All authors approved the final version of the manuscript.

## Acknowledgements

None.

## Supplementary Material

**Supplementary Table S1.**
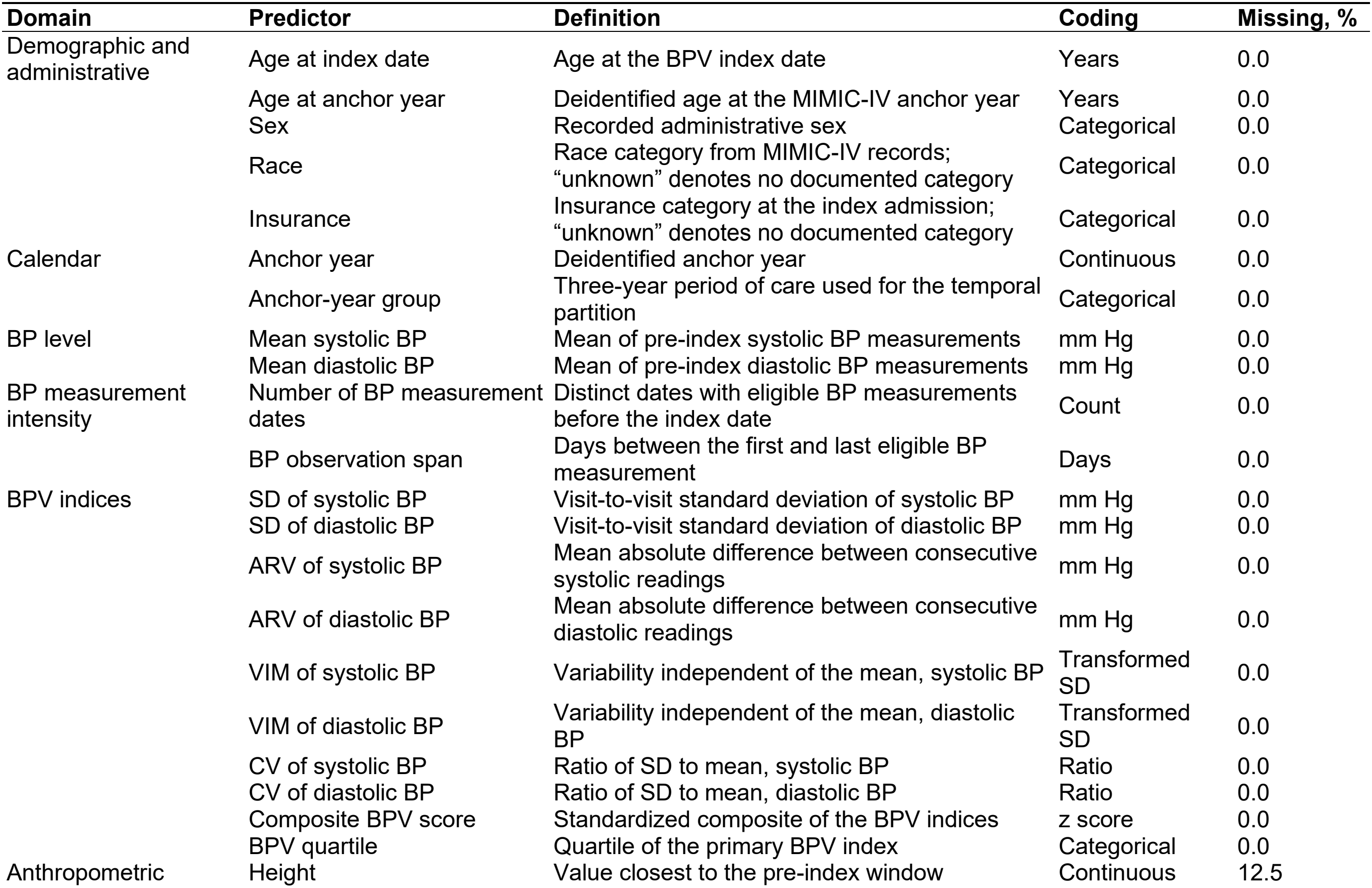
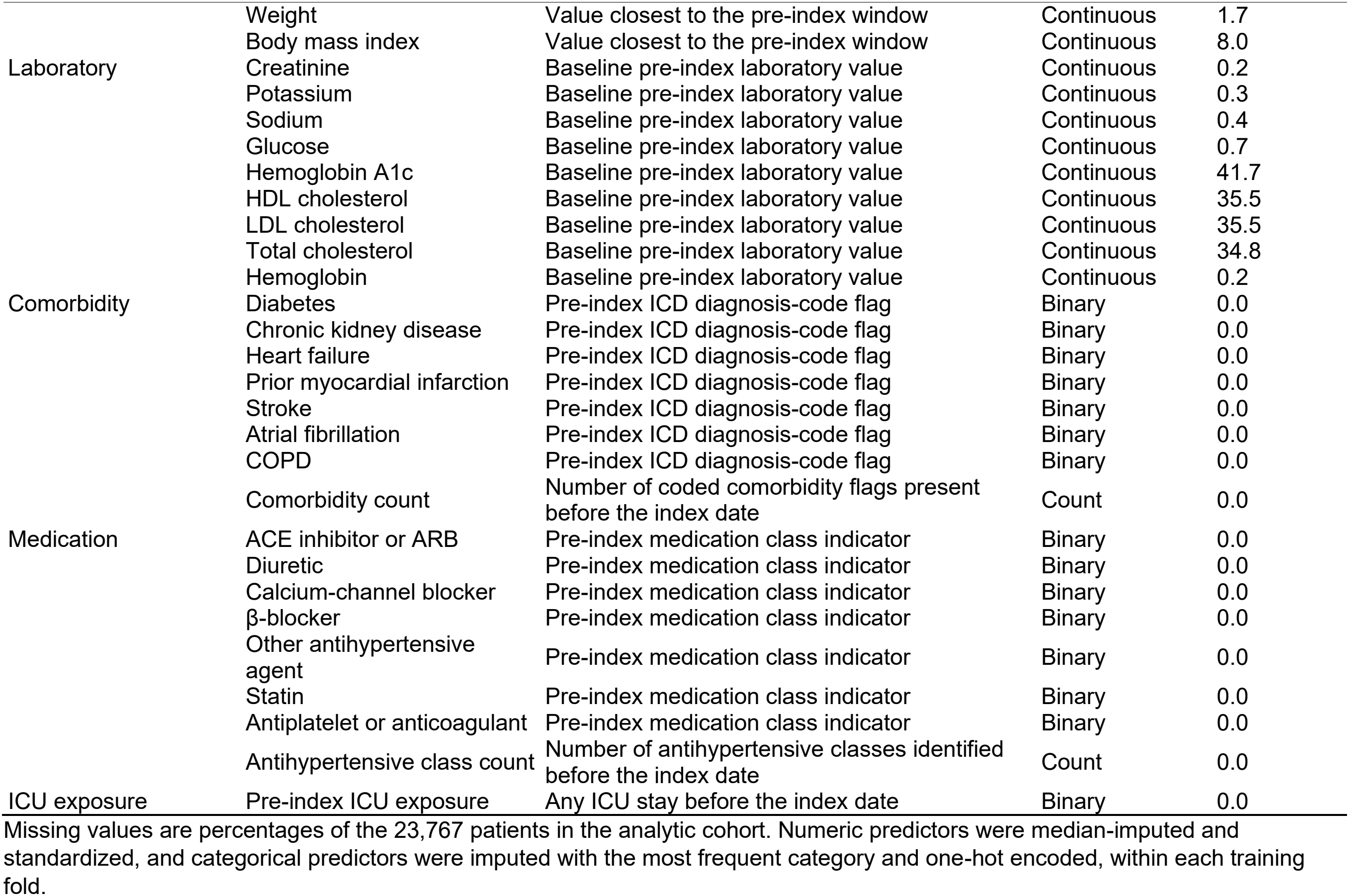
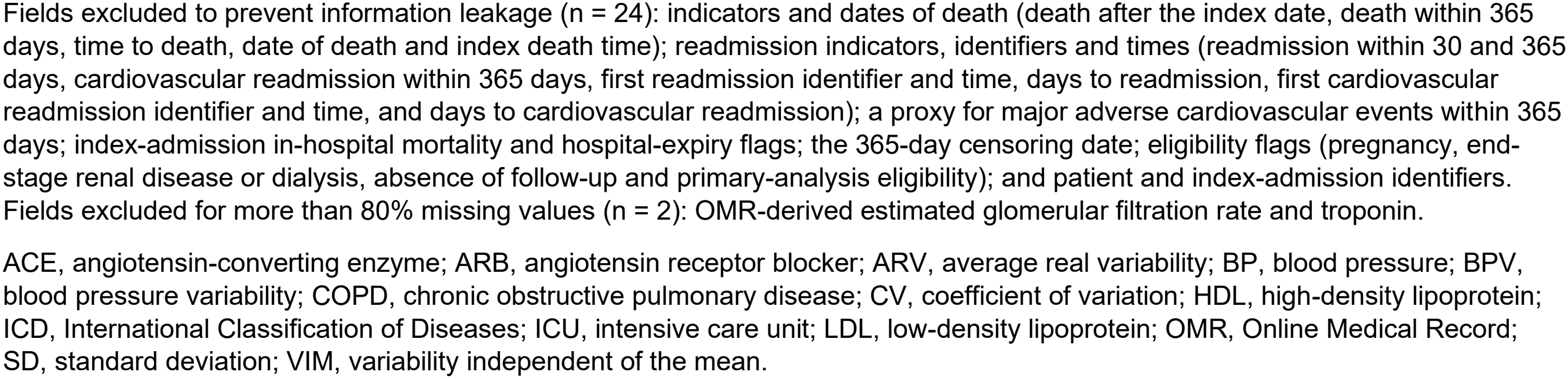
Candidate predictors: definitions, coding and missing values

**Supplementary Table S2.** Pairwise comparisons of discrimination between algorithms in the temporal validation set.

| **Comparison** | **Difference in AUROC (95% CI)** | ***P*** | **Difference in AUPRC (95% CI)** | ***P*** |
|---|---|---|---|---|
| XGBoost vs random forest | 0.016 (0.007 to 0.025) | < 0.002 | 0.045 (0.018 to 0.072) | < 0.002 |
| XGBoost vs elastic-net logistic regression | 0.054 (0.038 to 0.071) | < 0.002 | 0.173 (0.127 to 0.215) | < 0.002 |
| Random forest vs elastic-net logistic regression | 0.038 (0.024 to 0.055) | < 0.002 | 0.128 (0.084 to 0.165) | < 0.002 |

Paired patient-level bootstrap with 1,000 resamples of the validation set (4,312 patients; 383 deaths). Two-sided *P* values are twice the smaller proportion of resampled differences on either side of zero; none of the resampled differences crossed zero, and *P* values below 0.002 cannot be resolved with 1,000 resamples.
AUPRC, area under the precision–recall curve; AUROC, area under the receiver operating characteristic curve; CI, confidence interval.

**Supplementary Table S3.**
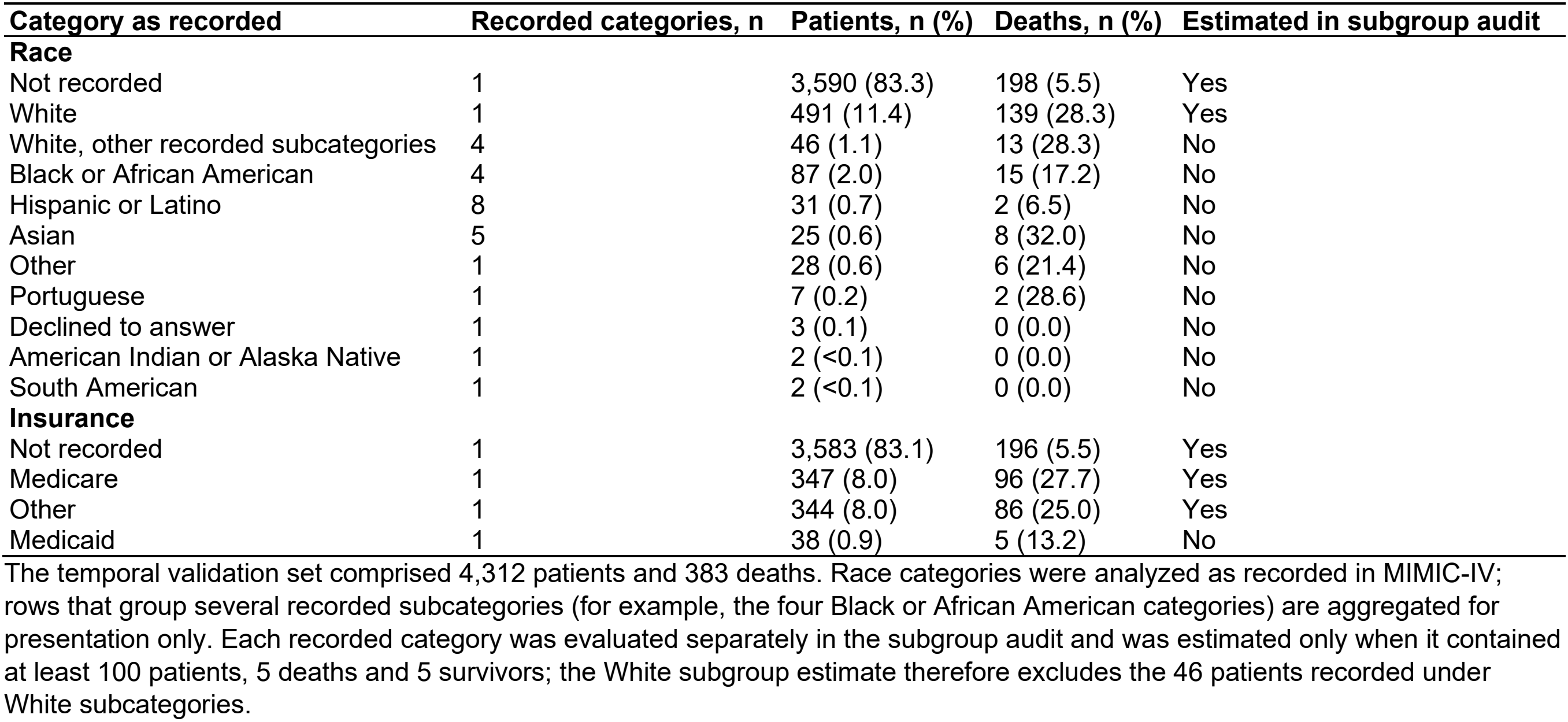
Composition of the temporal validation set by recorded race and insurance category.

| **Category as recorded** | **Recorded categories, n** | **Patients, n (%)** | **Deaths, n (%)** | **Estimated in subgroup audit** |
|---|---|---|---|---|
| **Race** |  |  |  |  |
| Not recorded | 1 | 3,590 (83.3) | 198 (5.5) | Yes |
| White | 1 | 491 (11.4) | 139 (28.3) | Yes |
| White, other recorded subcategories | 4 | 46 (1.1) | 13 (28.3) | No |
| Black or African American | 4 | 87 (2.0) | 15 (17.2) | No |
| Hispanic or Latino | 8 | 31 (0.7) | 2 (6.5) | No |
| Asian | 5 | 25 (0.6) | 8 (32.0) | No |
| Other | 1 | 28 (0.6) | 6 (21.4) | No |
| Portuguese | 1 | 7 (0.2) | 2 (28.6) | No |
| Declined to answer | 1 | 3 (0.1) | 0 (0.0) | No |
| American Indian or Alaska Native | 1 | 2 (<0.1) | 0 (0.0) | No |
| South American | 1 | 2 (<0.1) | 0 (0.0) | No |
| **Insurance** |  |  |  |  |
| Not recorded | 1 | 3,583 (83.1) | 196 (5.5) | Yes |
| Medicare | 1 | 347 (8.0) | 96 (27.7) | Yes |
| Other | 1 | 344 (8.0) | 86 (25.0) | Yes |
| Medicaid | 1 | 38 (0.9) | 5 (13.2) | No |

The temporal validation set comprised 4,312 patients and 383 deaths. Race categories were analyzed as recorded in MIMIC-IV; rows that group several recorded subcategories (for example, the four Black or African American categories) are aggregated for presentation only. Each recorded category was evaluated separately in the subgroup audit and was estimated only when it contained at least 100 patients, 5 deaths and 5 survivors; the White subgroup estimate therefore excludes the 46 patients recorded under White subcategories.

